# Population-Level Health Burden Of Rhinovirus, Influenza Virus, And Sars-Cov-2 Among Adults: A Multi-Season Analysis In The Netherlands, October 2022– September 2025

**DOI:** 10.64898/2026.12.04.26369636

**Authors:** Gesa Carstens, Wanda Han, Ryanne Jaarsma, Susan van den Hof, Dirk Eggink, Albert Jan van Hoek

## Abstract

**Introduction:** Rhinovirus may be an under-recognized contributor to community respiratory infectious disease burden.

**Aim:** To compare the health impact of rhinovirus with influenza virus and SARS-CoV-2 among adults in the Netherlands.

**Methods:** We used data from Infectieradar, a participatory surveillance system (October 2022–September 2025), including weekly symptom reporting and sample collection from symptomatic participants for multiplex-PCR testing. Weekly incidence of self-reported acute respiratory infections (ARI) in adults (15–75 years) was weighted to represent the Dutch population. We estimated weekly and annual incidence of ARI, multi-symptom (> 6) febrile infections, absenteeism, and general practitioner (GP) visits by pathogen. Associations with health indicators were analysed using regression models adjusted for age, sex, and comorbidities.

**Results:** We analysed 2.2 million symptom reports and 26,000 samples from 27,000 participants. At the individual-level, SARS-CoV-2 and influenza virus infections were associated with lower self-reported health, more symptoms, GP visits, absenteeism, and medication use than rhinovirus. At the population-level, rhinovirus infections had the highest annual incidence (91,000–100,000 per 100,000 person-years), compared to SARS-CoV-2 (41,000–68,000) and influenza virus (10,000–22,000). Annual incidence of multi-symptom infections was comparable between rhinovirus and influenza virus (6,000-7,000 vs. 5,500-10,000) and highest for SARS-CoV-2 (12,000-15,000). Rhinovirus accounted for a persistent burden of absenteeism (9,000-10,000) and GP visits (4,000-5,000), exceeding influenza. SARS-CoV-2 had the highest absenteeism and GP visits during the first two seasons, declining to levels comparable to rhinovirus in the last season.

**Conclusion:** Despite causing milder illness at the individual-level, rhinovirus infections contribute substantially to community respiratory infectious disease burden, absenteeism, and GP visits.

## INTRODUCTION

Respiratory viruses are a major cause of morbidity and healthcare utilization worldwide (1). Influenza viruses and SARS-CoV-2 are associated with substantial healthcare burden during peak periods of transmission. Consequently, their impact on healthcare has been extensively studied (2). By contrast, human rhinovirus, causative agent of the ‘common cold’, has received comparatively limited attention. However, rhinoviruses are among the most frequently detected respiratory pathogens in community and hospital settings (3–8).

The epidemiology of rhinovirus differs substantially from that of influenza viruses and SARS-CoV-2. Influenza viruses cause seasonal peaks of infections with substantial hospitalization burden, while SARS-CoV-2 is still establishing its long-term circulation pattern but has displayed periods of peak transmission in previous years (9, 10). In contrast, rhinoviruses circulate year-round and are characterized by frequent reinfections and generally milder illnesses (10). These patterns likely reflect differences in viral biology, immune responses, and durability of protective immunity. Although rhinovirus infections are typically less severe at the individual-level, their high circulation may translate into a substantial cumulative disease burden at the population-level.

Current surveillance systems for respiratory infections rely largely on healthcare encounters, including general practitioner consultations and hospital admissions. Although essential for monitoring trends and outbreak detection, such systems predominantly capture the more severe end of the clinical spectrum and are therefore likely to underestimate the community-based incidence and health burden of respiratory infections (11). This limitation may be particularly relevant for rhinoviruses, for which a large proportion of infections are managed outside the healthcare system. Community-based surveillance systems integrating syndromic and virological data provide an opportunity to quantify respiratory virus burden independent of healthcare-seeking behaviour (12).

Using data from Infectieradar, a large-scale, year-round participatory surveillance system with weekly symptom reporting and virological testing, we quantified and compared the health burden of acute respiratory infections (ARI) attributable to rhinoviruses, influenza viruses, and SARS-CoV-2 across three seasons in the Netherlands (2022-2025). By integrating virological, syndromic, and population-weighted incidence data, we aimed to characterize how distinct transmission patterns shape the health burden of respiratory viruses in the adult population.

## METHODS

### Study population

We analysed data from a large community participatory surveillance system (Infectieradar) in the Netherlands using data from 1st of October 2022 – 30th of September 2025. Data are analysed and presented per season-year (1st of October – 30^th^ of September). The study design of Infectieradar has been described in detail previously (13). Briefly, upon registration participants complete an intake questionnaire collecting sociodemographic and medical background data. Subsequently, participants receive weekly questionnaires asking whether they experienced symptoms consistent with ARI (defined as reporting at least one of the following symptoms: cough, dyspnoea, runny nose, a sore throat).

Symptomatic participants are additional questions regarding their symptoms, medication usage, healthcare-seeking behaviour, and health status (on a scale from 0 to 100) in the previous week.

If participants reported symptoms in consecutive weekly questionnaires, they were asked whether these symptoms belonged to the same infection episode. Thus, symptoms could be reported multiple times within one episode, and participants could experience multiple episodes during the study. Weeks without a questionnaire were assumed symptom-free.

### Virological sampling and laboratory testing

A subset of the Infectieradar cohort participates in a self-swabbing study (13). These participants receive a self-sampling kit upon registration to collect nose- and throat swabs (NTS). Each week, a random sample of up to 200 participants who report ARI symptoms is invited to provide an NTS. The collected samples are tested for a range of respiratory viruses, including adenovirus, bocavirus, influenza virus A and B, human metapneumovirus, seasonal human coronaviruses (NL63, HKU1, OC43, 229E), parainfluenza viruses (types 1– 4), respiratory syncytial virus (RSV-A, RSV-B), rhino-/enterovirus, SARS-CoV-2, and MERS-CoV, using multiplex real-time PCR (RespiFinder 2SMART, PathoFinder, the Netherlands). In our analyses, we combined influenza A and B and presented them together as influenza virus. Because the used multiplex test cannot distinguish between rhinovirus and enterovirus, additional in-house typing was performed on a representative subset of samples with >95% of these being rhinovirus positive. Therefore, in the main text and results, we refer to these detections collectively as rhinovirus. Samples testing positive for more than one pathogen were removed from the data due to possible differences in clinical representation of the combined infections.

Between 1st of October 2022 and 1st of October 2024, in response to the ongoing need for SARS-CoV-2 monitoring, participants who reported a positive SARS-CoV-2 self-test result in the past two days were asked to submit an NTS. These samples were tested for the presence of SARS-CoV-2 using RT-PCR and did not undergo multiplex testing. This targeted sampling of participants with positive self-tests led to an overrepresentation of SARS-CoV-2 in the total number of laboratory-analysed samples during the first two season-years. Differences in sampling procedures between study periods were addressed using a reweighting approach to estimate pathogen-specific proportions among all ARI cases. Estimates were based on the proportion of SARS-CoV-2 positive self-tests in the population with ARI symptoms and pathogen detection in the random sample. Uncertainty was quantified using bootstrap resampling. A detailed description of the methodology is provided in **Supplementary material A**.

### Statistical analysis

To avoid overestimating weekly ARI incidence from participants who joined Infectieradar when symptomatic, we excluded each participant’s first weekly questionnaire and only included those with at least two submissions. Weekly ARI incidence was calculated as the number of participants reporting new ARI symptoms (onset ≤5 days before reporting) divided by all questionnaires submitted that week.

#### Weighting of the weekly ARI incidence to the Dutch population

To obtain a weekly ARI incidence representative of the Dutch population, we used post-stratification weighting. Population distributions were derived from 2023 data from Statistics Netherlands (CBS). Strata were based on sex, 10-year age groups (15–24, 25–34, 35–44, 45–54, 55–64, 65–75 years), and educational level (lower, middle, bachelor, and master level). For each stratum *h* , a weight *w_h_* was calculated as *w_h_* = *N_h_*/*n_h_*, where N_h_ denotes the CBS population size and *n_h_* the number of study participants in stratum *h*. Weighted incidence estimates were obtained using the survey package in R (14).

#### Individual-level health burden and healthcare utilization

To compare the individual-level health burden and healthcare utilization across pathogens we performed several regression analyses. Specifically, we used a Poisson regression model to assess the number of symptoms reported during infection episodes, and a linear regression model to evaluate the lowest health status reported during infection. Additionally, logistic regression models were applied to examine the likelihood of visiting a GP, taking pain medication, taking sick leave, and taking cough medication during infection. Sick leave was treated as a binary variable, indicating whether a participant reported at least one day off work or school. All analyses were stratified by season-year and adjusted for age group (<25, 25–39, 40–49, 50–64, 65+), sex, and the presence of any comorbidities (diabetes, asthma, cardiovascular diseases, lung disease (e.g., emphysema, COPD), immunodeficiency). Rhinovirus was used as the reference category. Results are reported as incidence rate ratios (IRRs), beta coefficients, or odds ratios (ORs) with 95% confidence intervals.

#### Differences in symptom reporting

We assed possible differences in symptom reporting between infections by different pathogens by performing multivariable logistic regression models per symptom. All models were adjusted for age group, sex and presence of comorbidities. Participants infected with rhinovirus were used as reference group.

#### Estimation of weekly pathogen burden

The weekly incidence of symptomatic respiratory infections attributable to each pathogen was estimated as:

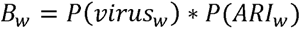

With:

-p(virus_w_) : The proportion of tested samples positive for a given pathogen per week

-p(ARI_w_) : The proportion of participants reporting new ARI symptoms per week weighted to the Dutch population

Uncertainty in pathogen-specific proportions was quantified using non-parametric bootstraps. Point estimates were obtained as the median of the bootstrap distribution, and 95% confidence intervals were derived from the 2.5th and 97.5th percentiles.

Additionally, we estimated the weekly incidence of multi-symptom febrile infections attributable to each pathogen, as a proxy for infections associated with higher disease burden. We defined multi-symptom febrile infections as having more than 6 symptoms (75^th^ percentile of the number of reported symptoms among all symptomatic participants) one of which had to be fever. Next, we estimated the weekly incidence of multi-symptom febrile infections as:

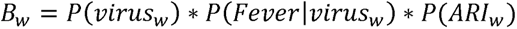

With:

-*p*(*virus_w_*): The proportion of tested samples positive for a given pathogen per week

-*p*(*fever|virus_w_*): The proportion of individuals reporting more than 6 symptoms including fever given an infection with one of the three pathogens per week

-*p*(*ARI_w_*): The proportion of participants reporting new ARI symptoms per week weighted to the Dutch population

Uncertainty around the estimates was obtained using 1,000 Monte Carlo Simulations. Finally, weekly burden estimates of symptomatic and multi-symptom infections were aggregated per season-year.

To interpret weeks with low or no pathogen-detection, we calculated the surveillance sensitivity, i.e. the minimum incidence of symptomatic infections that our sampling scheme would have detected with 95% probability, given the weekly number of NTS and ARI incidence (**Supplementary Figure S1 and supplementary material B and C**).

To estimate annual sick-leave rates among participants infected with rhinovirus, influenza, or SARS-CoV-2, we multiplied the weekly incidence of symptomatic infections for each pathogen by the corresponding proportion of participants who reported taking at least one day of sick leave that week. In addition, we calculated the annual rates of participants who took more than three days of sick leave.

## RESULTS

### Participants and sample collection

During the study period, over 27,000 participants submitted approximately 2.2 million questionnaires (10,000–15,000 participants per week; median 41 reports per participant [IQR 10–128]), reporting almost 120,000 ARI and provided around 26,000 NTS for virological testing (**Supplementary Table S1**). The study population was predominantly female (59%), older (67% >50 years), with a high level of education (61%, **Table 1**). Among NTS with one of the three pathogens detected, rhinovirus was most frequent (n = 5,020), followed by SARS-CoV-2 (n = 2,884, after correction for sampling differences) and influenza virus (n = 772, **Supplementary Table S2**) accounting for 32.2%, 18.5% and 4.9% of all samples with a pathogen detected (n = 15,612), respectively. Age and sex distributions were similar across pathogen-positive samples. Cohort characteristics and the number of positive samples per season-year are shown in **Supplementary Table S1 and S2**.

**Table 1:** Participant characteristics of Infectieradar, the Netherlands, October 2022-September 2025.

|  | **All participants** | **Participants with Rhinovirus** | **Participants with SARS-CoV-2** | **Participants with Influenza** |
|  | **N = 27,678** | **N = 3,849<sup>1</sup>** | **N = 1,256<sup>1</sup>** | **N = 761<sup>1</sup>** |
|---|---|---|---|---|
| Sex |  |  |  |  |
| Male | 11,389 (41%) | 1,406 (37%) | 485 (39%) | 291 (38%) |
| Female | 16,222 (59%) | 2,434 (63%) | 767 (61%) | 467 (62%) |
| Age group (years) |  |  |  |  |
| <25 | 905 (3%) | 82 (2%) | 13 (1%) | 19 (3%) |
| 25-39 | 4,006 (14%) | 608 (16%) | 143 (11%) | 132 (17%) |
| 40-49 | 4,387 (16%) | 690 (18%) | 207 (16%) | 150 (20%) |
| 50-64 | 10,715 (39%) | 1,471 (38%) | 509 (41%) | 290 (38%) |
| 65+ | 7,659 (28%) | 998 (26%) | 384 (31%) | 170 (22%) |
| Education level |  |  |  |  |
| lower/none | 523 (2%) | 29 (1%) | 9 (1%) | 3 (1%) |
| Middle | 10,206 (37%) | 1,134 (30%) | 410 (33%) | 228 (30%) |
| Higher | 16,566 (61%) | 2,655 (70%) | 827 (66%) | 526 (69%) |
| Smoking | 2,620 (10%) | 239 (6%) | 73 (6%) | 44 (6%) |
| Allergy | 10,150 (37%) | 1,468 (38%) | 515 (41%) | 297 (39%) |
| No comorbidities | 21,005 (76%) | 2,959 (77%) | 935 (74%) | 582 (76%) |
| Co-morbidities |  |  |  |  |
| Asthma | 2,263 (8%) | 337 (9%) | 117 (9%) | 80 (11%) |
| Diabetes | 1,158 (4%) | 108 (3%) | 26 (2%) | 24 (3%) |
| Chronic lung disease | 744 (3%) | 70 (2%) | 25 (2%) | 8 (1%) |
| Cardiovascular disease | 2,706 (10%) | 341 (9%) | 158 (13%) | 68 (9%) |
| Chronic kidney disease | 175 (1%) | 20 (1%) | 5 (1%) | 3 (1%) |
| Immunodeficiency | 993 (4%) | 152 (4%) | 48 (4%) | 32 (4%) |

<sup>1</sup>Participants can have more than one infection during the study period and can submit more than one sample

### Weekly pathogen circulation

Rhinovirus was detected year-round, reaching up to 40% of the positive samples (mean 26.6% [IQR 16.9%-28.0%]), only declining during weeks with high influenza virus activity in the 2023/2024 and 2024/2025 respiratory season and high SARS-CoV-2 activity in 2023/2024 (**Figure 1**). Influenza virus showed high detections from December to April, while almost absent outside of this period. SARS-CoV-2 patterns differed by season-year: high detection during influenza activity in December-April 2022/2023, just before the influenza virus peak in December 2023/2024, and in July 2024 outside the traditional respiratory season. In 2024/2025 SARS-CoV-2 showed less pronounced circulation although with a similar trend as the year before showing the lowest circulation in early spring. During a 21-week off-season period in 2024 with no influenza detections, the upper 95% bound of the influenza incidence was estimated to be 6.13 per 100,000 participants per week, i.e. any sustained influenza incidence above this upper limit would have been very unlikely to escape detection under our surveillance design (**Supplementary Table S3**).

**Figure 1:**
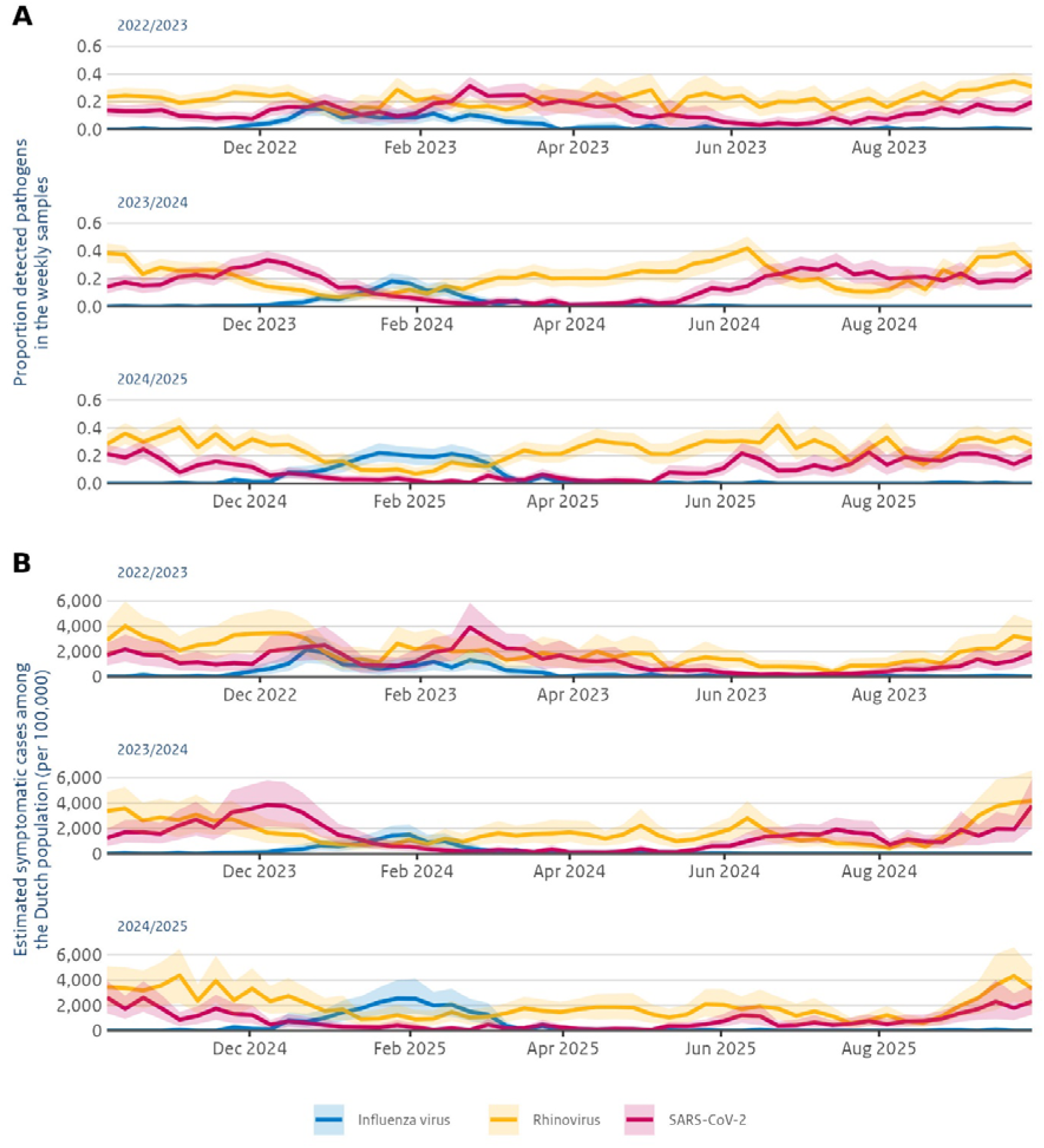
Weekly proportion of tested respiratory samples and estimated symptomatic infections from Infectieradar, the Netherlands, October 2022-September 2025. (A) Proportions of weekly tested respiratory samples testing positive for rhinovirus, influenza virus and SARS-CoV-2. Proportions are based on randomly sampled participants with acute respiratory infection (ARI) who submitted nose and throat swabs. Proportions for seasons 2022/2023 and 2023/2024 were corrected to account for differences in sampling strategy. Ribbons indicate 95% CI from 1,000 bootstraps. (B) Estimates of weekly symptomatic infections attributable to rhinovirus, influenza virus and SARS-CoV-2 in the Dutch population. Estimates are calculated as the product of the weekly proportion of positive samples from participants with acute respiratory symptoms (ARI) and the proportion of participants reporting ARI symptoms per week weighted to the Dutch population. Ribbons indicate 95% CI from 1,000 Monte Carlo simulations.

### Individual-level health burden and healthcare utilization

Overall, influenza virus and SARS-CoV-2 infection caused a higher individual-level burden than rhinovirus infections. Across seasons, influenza virus and SARS-CoV-2 infections were associated with 1.3-1.8 times more symptoms and lower self-reported health status than rhinovirus infection; approximately 15-20 points lower for influenza, and 5-10 points lower for SARS-CoV-2 (**Figure 2; Supplementary Table S4**). Moreover, participants infected with influenza virus and SARS-CoV-2 infection had 5-7 times and 2 times higher odds of visiting the GP, respectively, compared to those with rhinovirus. The odds of taking sick leave of at least one day were higher for participants with influenza virus and SARS-CoV-2 (OR 7-8 and 3-4, respectively). Lastly, participants with influenza virus and SARS-CoV-2 had higher odds of taking pain medication (OR 5-6 and 2-3, respectively), while only influenza virus infections were associated with 2-3 times higher odds of taking cough medication compared to rhinovirus infections. Overall, infection with influenza virus and SARS-CoV-2 caused a higher individual-level burden than an infection with rhinovirus.

**Figure 2:**
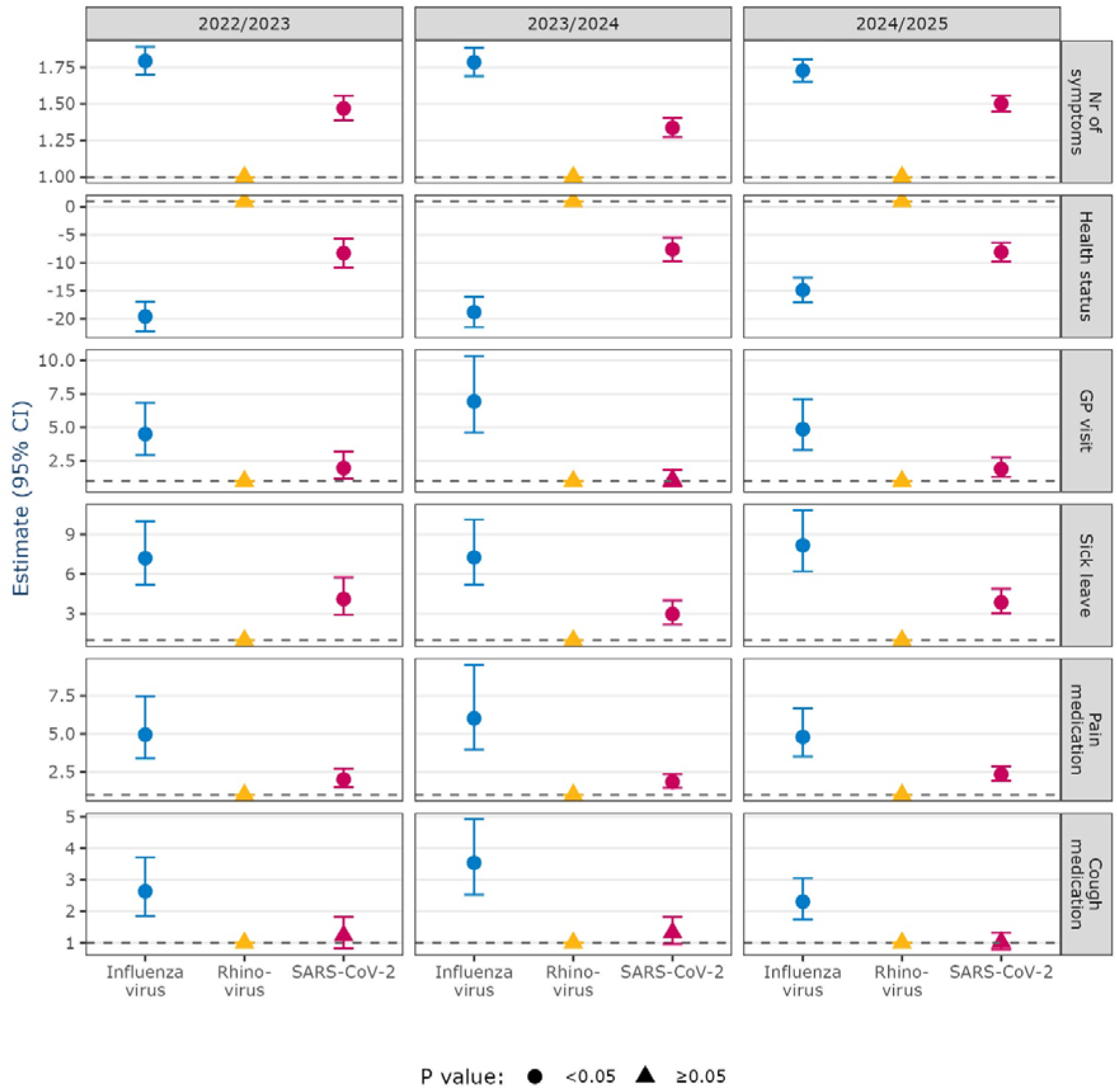
Regression estimates of health indicators per pathogen and season in Infectieradar participants, The Netherlands, October 2022-September 2025. Incidence risk ratios (Number of symptoms), regression coefficients (Health status), and odds ratios (GP visit, taking sick leave, pain medication and cough medication) from regression models adjusted for age group, sex, and presence of co-morbidities using rhinovirus as reference group. Shapes of the estimates indicate significance level with circles indicating significant estimates with p-values <0.05 and triangles indicating p-values ≥0.05.

### Differences in reported symptoms

Reported symptoms differed between rhinovirus, influenza virus, and SARS-CoV-2 infections (**Figure 3; Supplementary Table S5**). Participants infected with influenza virus or SARS-CoV-2 had higher odds for most of the symptoms, particularly systemic symptoms such as fever (influenza virus OR: 12.9 (11.0-15.0 95% CI) and SARS-CoV-2 OR 4.4 (3.9-5.1 95% CI)), chills (influenza virus OR: 11.1 (9.5-12.9 95% CI) and SARS-CoV-2 OR 3.7 (3.3-4.3 95% CI)), and muscle or joint pain (influenza virus OR: 7.3 (6.3-8.5 95% CI) and SARS-CoV-2 OR 3.7 (3.2-4.2 95% CI). In contrast, the odds of reporting sore throat and rhinorrhoea were lower among participants with influenza virus compared to those with rhinovirus (OR: 0.6 (0.6-0.7 95% CI) and OR: 0.6 (0.5-0.7 95% CI), respectively).

**Figure 3:**
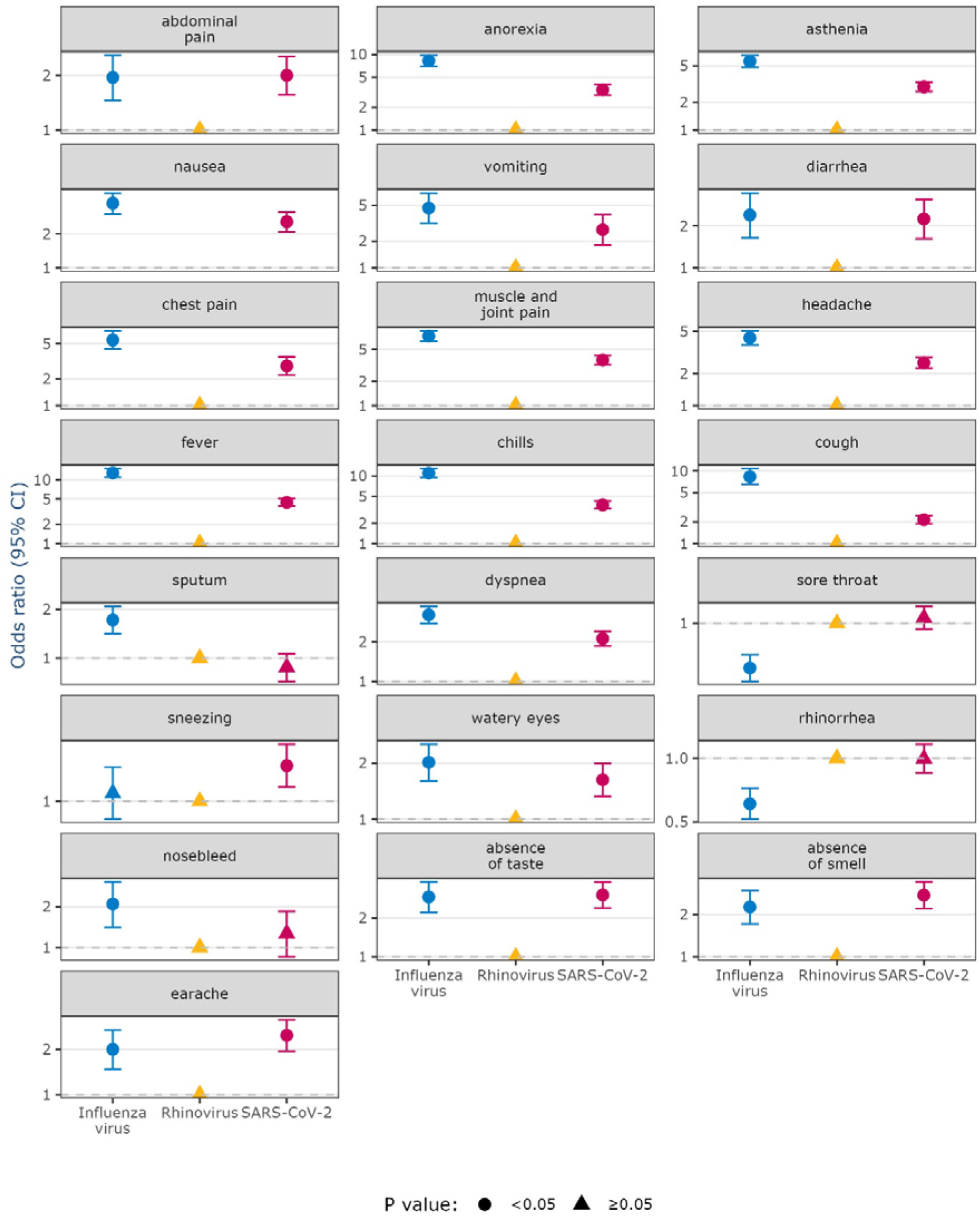
Symptom reporting per pathogen in Infectieradar participants, the Netherlands, October 2022-September 2025. Regression estimates of symptoms reported per pathogen. Odds ratios are from regression models adjusted for age group, sex, and presence of co-morbidities using rhinovirus as reference group. Shapes of the estimates indicate significance level with circles indicating significant estimates with p-values <0.05 and triangles indicating p-values ≥0.05.

### Annual cumulative health burden

Next, we estimated the cumulative health burden of symptomatic infections in the overall general population, attributable to each of the three pathogens. Across all three seasons, rhinovirus accounted for the highest incidence of symptomatic infections, with around 100,000 infections per 100,000 person-years (**Figure 4A; Supplementary Table S6**). The point estimates of the cumulative SARS-CoV-2 incidence per season are 64%, 76% and 41% of that for rhinovirus.

**Figure 4:**
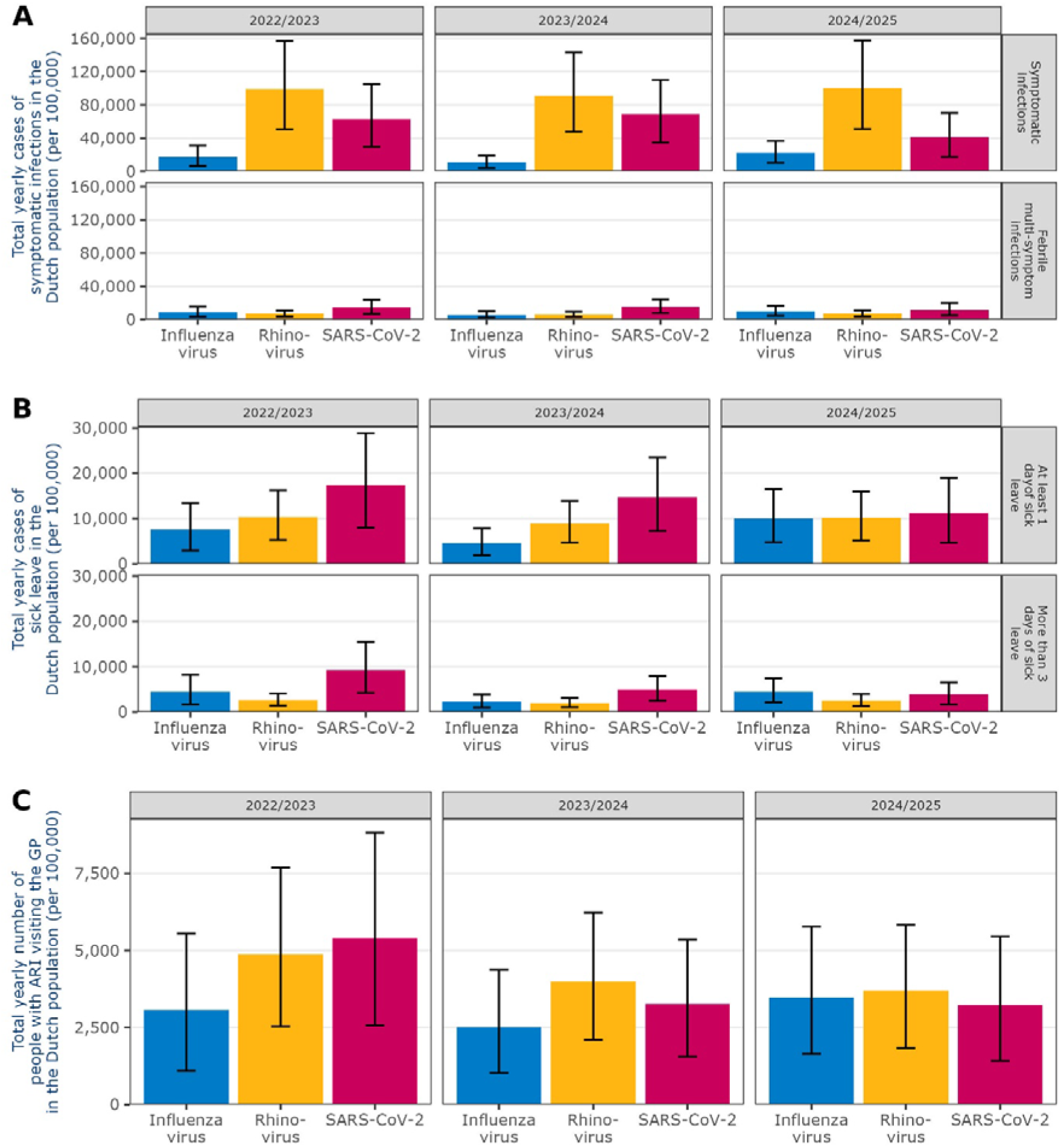
Population-level health burden per pathogen in Infectieradar, the Netherlands, October 2022-September 2025. (A) Top panel summarizes the total yearly cases of acute respiratory infections in the Netherlands caused by SARS-CoV-2, rhinovirus and influenza virus per 100,000 persons per season-year. The lower panel shows the total yearly febrile multi-symptom infections (at least six symptoms including fever) caused by SARS-CoV-2, rhinovirus and influenza virus per 100,000 persons per season-year. (B) Top panel summarizes the total yearly rates of sick leave among individuals with symptomatic infections in the Netherlands attributable to SARS-CoV-2, rhinovirus and influenza virus per 100,000 persons per season-year. The lower panel shows the total yearly rates of sick leave of more than three days among individuals infected with SARS-CoV-2, rhinovirus and influenza virus per 100,000 persons per season-year. (C) The three panels summarize the total yearly GP visits among individuals with symptomatic infections in the Netherlands attributable to SARS-CoV-2, rhinovirus and influenza virus per 100,000 persons per season-year. Error bars indicate 95% CI from 1,000 Monte Carlo simulations.

For febrile multi-symptom infections (≥ 6 symptoms including fever), SARS-CoV-2 had the highest point estimates across all three seasons, around 12,000-14,000 per 100,000 person-years (**Figure 4A; Supplementary Table S6**). The incidence of febrile multi-symptom infections attributable to influenza virus was similar or slightly lower to that for rhinovirus; approximately 6,000-10,000 versus 6,000-7,000 per 100,000 person-years, respectively. Age-stratified estimates indicate higher incidences of both all symptomatic and febrile multi-symptom infections in participants <65 years compared to those 65+ years, across all pathogens and season-years reflecting higher weekly ARI incidence in the younger age group (**Supplementary Figure S2 and S3**).

In the 2022/2023 and 2023/2024 season, SARS-CoV-2 infections accounted for the highest incidence rates (approximately 15,000-17,000 per 100,000 person years) of at least one day of sick leave, rhinovirus intermediate (around 9,000-10,000 per 100,000) and influenza virus infections for the lowest (approximately 4,500-7,500 per 100,000) (**Figure 4B** and **Supplementary Table S7**). Differences between pathogens were small in the 2024/2025 season (approximately 10,000-11,000 per 100,000). SARS-CoV-2 showed a decreasing incidence in leave rates over the three seasons (approximately 9,000-4,000 per 100,000 for sick leave of more than three days). For sick leave episodes more than three days, influenza accounted for slightly higher or similar rates than rhinovirus.

Point estimates indicate that in the 2022/2023 season, influenza virus infections accounted for the lowest number of GP visits (about 3,000 per 100,000), while rhinovirus and SARS-CoV-2 infections were somewhat higher at approximately 5,000 and 5,500 visits per 100,000, respectively (**Figure 4C, Supplementary Table S8**). In 2023/2024, the number of GP visits declined for all three pathogens (to around 4,000, 2,500 and 3,000 visits per 100,000 for rhinovirus, influenza virus and SARS-CoV-2, respectively). In the last season, the differences between pathogens largely disappeared, with all three associated with approximately 3,500 GP visits per 100,000.

## DISCUSSION

In this large-scale, year-round participatory surveillance study, we were able to quantify and compare the health burden of ARI attributable to rhinovirus, influenza virus, and SARS-CoV-2 across three consecutive seasons in the Netherlands. During our study period, over 27,000 participants completed 2.2 million questionnaires reporting 120,000 ARI. Among submitted NTS testing positive, 32.2% were positive for rhinovirus, 18.5% for SARS-CoV-2 and 4.9% for influenza virus. At the individual level, influenza virus and SARS-CoV-2 were associated with higher symptom burden and greater healthcare use than rhinovirus. However, across all three seasons, rhinovirus accounted for the highest incidence of symptomatic infections. For febrile multi-symptom infections, the incidence attributable to rhinovirus was comparable to that of influenza virus.

Rhinovirus emerged as the most frequently detected respiratory pathogen among adults with symptomatic ARI, underscoring its significant contribution to community illness burden. Our incidence estimates correspond to approximately one symptomatic rhinovirus infection per person per year, compared to one SARS-CoV-2 infection every one to two years, and one influenza virus infection every five to ten years. However, the infection burden might not be evenly distributed across individuals: in our study population, about 25% of individuals did not report any symptomatic ARI per year, whereas roughly 50% experienced more than one episode per year (**Supplementary Table S9**).

Although rhinovirus is traditionally viewed as a cause of mild upper respiratory tract infections, recent studies increasingly highlight its impact on both community and hospital settings (3, 15, 16). Several studies have demonstrated that rhinovirus can be associated with considerable morbidity, particularly in vulnerable groups such as the elderly and those with comorbidities (4, 7). However, systematic data of burden among the general population was lacking. We show that its year-round circulation contributes to a substantial burden on health and absenteeism, and GP visits, suggesting that the public health importance of rhinovirus may have been underestimated.

Interestingly, for influenza virus, we observed periods of up to 21 consecutive weeks without a single positive sample, out of about 120 weekly samples generating a positive PCR. We estimated that during this period the upper limit of undetected influenza virus incidence under our study design would have been very low (6.13 cases per 100,000 individuals per week), which, given also the continuous nature of our surveillance, strongly supports the hypothesis that influenza transmission is not sustained year-round within the Dutch population but instead depends on recurrent reintroduction or migration of viral strains from elsewhere (17, 18). The need of influenza viruses to escape pre-existing immunity through antigenic drift might require newly introduced strains to allow and establish transmission within the population (19). For SARS-CoV-2, by contrast, we did not observe a single week during the study period without at least one positive sample, although incidence fluctuated substantially over time. This pattern is consistent with low but sustained local transmission during periods of reduced incidence. Although partial cross-immunity persists between variants, rapid spike protein evolution under global immune pressure, together with sustained transmission and waning immunity, may support relatively frequent reinfections and thereby contribute to continued viral circulation (19). Rhinovirus presents yet another pattern: circulation remains high throughout the year, with no comparable seasonal interruption, although we observed lower circulation during periods of heightened circulation of influenza and SARS-CoV-2 (20). Its large number of serotypes enables frequent reinfections and limits the development of long-lasting immunity (21, 22). However, the extent to which this persistent circulation is facilitated by the substantial antigenic and genetic diversity among the more than 160 recognized rhinovirus types represents an important area for future research on the ecological and epidemiological determinants of viral persistence (23, 24).

Our study has several limitations. First, the laboratory assay used for analysis of NTS did not distinguish between rhinovirus and enterovirus. Nonetheless, additional typing in a representative subsample indicated that approximately 95% of positives were rhinovirus, suggesting that misclassification is limited, but cannot be fully excluded. Second, we did not have information on rhinovirus serotypes and examined only the aggregated burden per pathogen. As a result, we could not assess differences between strains or variants, nor their potential impact on clinical presentation or transmission dynamics. Third, the ARI case definition used in this study was intentionally broad and may have captured symptoms due to non-infectious causes (e.g. allergies or environmental irritants including hay fever), possibly overestimating the weekly ARI incidence although we expect this effect to be small. Finally, our study population was not fully representative of the Dutch adult population, with an overrepresentation of older individuals, women, and participants with higher education levels. This may limit the generalizability of our findings. Although we applied statistical weighting to align our estimates with the national demographic structure, some residual selection bias is likely to remain.

Despite these limitations, our study possesses notable strengths. The large-scale, multi-year design combining syndromic surveillance with laboratory analyses, enabled comprehensive, year-round surveillance, capturing seasonal dynamics of respiratory viruses. The use of multiplex testing allowed for identification and comparison of rhinovirus, influenza virus, and SARS-CoV-2 infections within the same cohort. By directly comparing the epidemiological and clinical burden of these respiratory viruses in a large community-based sample, our study provides a robust and nuanced understanding of their relative impacts in the adult population, independent of healthcare-seeking behaviour. Moreover, our surveillance sensitivity calculations show that, with our current sampling scheme, we can detect pathogen circulation even at very low incidence levels and derive explicit upper bounds of influenza incidence during weeks with no detections, providing strong evidence that influenza was effectively absent in summer.

In conclusion, this large-scale, year-round participatory surveillance study demonstrates that rhinovirus is the most common cause of symptomatic ARI, and, although SARS-CoV-2 accounted for the largest incidence of febrile multi-symptom infections in the first two seasons, the incidence due to rhinovirus was comparable to that of influenza. Despite causing milder illness individually, rhinovirus infections contribute substantially to overall disease burden, absenteeism, and GP visits. These results highlight important differences in the epidemiology and clinical impact of circulating respiratory viruses and show the added value of community-based surveillance.

## CONTRIBUTORS

Conceptualization: GC, AJvH, DE, WH, SvdH. Data collection: AJvH, RJ, DE. Data verification and access to raw data: GC, AJvH, DE. Formal analysis: GC, AJH. Methodology: GC, RJ, AJvH, DE, WH, SvdH. Supervision: AJvH, SvdH, DE, WH. Writing -original draft: GC AJvH, SvdH, DE, WH. Writing -review and editing: GC, AJvH, RJ, WH, DE, SvdH. All authors consented to submitting the final manuscript version for publication and had final responsibility.

## ETHICS APPROVAL

The samples were collected as part of Infectieradar. The protocol for Infectieradar was shared with the Medical Ethics Review Committee Utrecht (reference number: WAG/avd/20/008757; protocol 20-131) and a formal waiver was obtained given the nature of data collection. All participants provided informed consent upon registration. Participants were eligible to withdraw from the study at any time. Individuals had to be 16 years or over to be able to participate.

## DATA SHARING AGREEMENT

The processed data required to reproduce the findings of this study are available from the corresponding author upon reasonable request. Due to confidentiality concerns, access to the raw data may be restricted.

## ACKNOWLEGDEMENTS

We thank the participants of Infectieradar for their weekly contributions and submission of samples. Without their contribution this project would not have been a success. Furthermore, we thank our colleagues who help maintain and run the Infectieradar-cohort and handle the samples. Developing and running this study has been a huge team effort.

