## Supplementary for "Population-Level Health Burden Of Rhinovirus, Influenza Virus, And Sars-Cov-2 Among Adults: A Multi-Season Analysis In The Netherlands, October 2022– September 2025"

Supplementary tables

Table S1: Overview of cohort characteristics per season-year

|  |  | **Season-year** | | |
| --- | --- | --- | --- | --- |
|  | **Total** | **2022/2023** | **2023/2024** | **2024/2025** |
| **Participants (n)** | 27,678 | 22,789 | 18,110 | 17,176 |
| **Weekly responses (median , IQR)** | 11,702 (10,924 – 12,476) | 13,194 (11,452-16,021) | 11,702 (10,858-12,208) | 11,465 (10,564-11,761) |
| **ARI episodes (n)** | 119,465 | 49,395 | 38,056 | 32,014 |
| **Tested swabs (n)** | 25,932 | 8,313 | 10,202 | 7,421 |
| **Percentage of positive swabs for any pathogen (%)** | 60.2% | 59.9% | 62.8% | 56.9% |

Table S2: Detected pathogens in nose- and throat swabs of a random subset of participants with acute respiratory symptoms, per season-year

|  |  | | **Season-year** | |
| --- | --- | --- | --- | --- |
|  | **Total** | **2022/2023** | **2023/2024** | **2024/2025** |
| **Rhino/Enterovirus (n)** | 5,020 | 1,544 | 1,751 | 1,725 |
| **Influenza (n)** | 772 | 219 | 206 | 347 |
| **SARS-CoV-2 (n)** | 2,884^1^ | 933^1^ | 1,254^1^ | 697 |
| ^1^After correction for differences in sampling methods across seasons | | | | |

Table S3: Estimated incidence of symptomatic influenza virus infections for contiguous weeks without influenza virus detections in the samples

| **Start week** | **End week** | **Number of weeks** | **Number of tests** | **Mean ARI incidence** | **Upper 95% incidence** |
| --- | --- | --- | --- | --- | --- |
| 2022-10-03 | 2022-10-10 | 2 | 461 | 0.154 | 99.8 |
| 2022-10-24 | 2022-10-31 | 2 | 395 | 0.0989 | 75.3 |
| 2023-05-08 | 2023-05-15 | 2 | 93 | 0.0490 | 159.0 |
| 2023-05-29 | 2023-07-24 | 9 | 952 | 0.0345 | 10.5 |
| 2023-08-21 | 2023-08-28 | 2 | 328 | 0.0502 | 45.3 |
| 2023-09-25 | 2023-10-02 | 2 | 352 | 0.0830 | 70.6 |
| 2023-10-16 | 2023-10-23 | 2 | 359 | 0.0987 | 82.2 |
| 2024-05-13 | 2024-05-20 | 2 | 195 | 0.0321 | 49.2 |
| 2024-06-10 | 2024-10-28 | 21 | 2,888 | 0.0635 | 6.13 |
| 2024-11-11 | 2024-11-18 | 2 | 311 | 0.0789 | 76.0 |
| 2025-04-28 | 2025-05-05 | 2 | 232 | 0.0413 | 53.2 |
| 2025-06-02 | 2025-06-09 | 2 | 260 | 0.0418 | 48.2 |
| 2025-06-23 | 2025-08-18 | 9 | 808 | 0.0299 | 11.1 |
| 2025-09-22 | 2025-09-29 | 2 | 317 | 0.103 | 97.5 |

Table S4: Results from regression analyses comparing health indicator variables of participants with SARS-CoV-2 and influenza with rhinoviruses

|  | **Nr of symptoms (IRR, 95% CI)** | **Health status (β, 95% CI)** | **GP visit (OR, 95% CI)** | **Pain medication (OR, 95% CI)** | **Cough medication (OR, 95% CI)** | **Sick leave^1^ (OR, 95% CI)** |
| --- | --- | --- | --- | --- | --- | --- |
| **2022/2023** | | | | | | |
| Rhinovirus | Ref. | Ref. | Ref. | Ref. | Ref. | Ref. |
| Influenza | 1.79 (1.70–1.89)* | -19.60  (-22.28 –  -16.93)* | 4.51 (2.94–6.84)* | 4.96 (3.39–7.48)* | 2.64 (1.85–3.72)* | 7.20 (5.19–9.99)* |
| SARS-CoV-2 | 1.47 (1.39–1.56)* | -8.27  (-10.86–  -5.68)* | 1.97 (1.17–3.21)* | 2.01 (1.49–2.73)* | 1.24 (0.82–1.82) | 4.11 (2.93–5.74)* |
| **2023/2024** | | | | | | |
| Rhinovirus | Ref. | Ref. | Ref. | Ref. | Ref. | Ref. |
| Influenza | 1.79 (1.69–1.89)* | -18.82  (-21.54–  -16.09)* | 6.94 (4.62–10.34)* | 6.01 (3.96–9.53)* | 3.55 (2.53–4.93)* | 7.26 (5.20–10.13)* |
| SARS-CoV-2 | 1.34 (1.27–1.40)* | -7.60  (-9.71–  -5.49)* | 1.10 (0.63–1.82) | 1.85 (1.45–2.36)* | 1.33 (0.95–1.82) | 2.98 (2.19–4.02)* |
| **2024/2025** | | | | | | |
| Rhinovirus | Ref. | Ref. | Ref. | Ref. | Ref. | Ref. |
| Influenza | 1.73 (1.65–1.81)* | -14.89  (-17.09–  -12.68)* | 4.86 (3.30–7.13)* | 4.79 (3.51–6.67)* | 2.31 (1.74–3.05)* | 8.18 (6.21–10.81)* |
| SARS-CoV-2 | 1.50 (1.45–1.56)* | -8.08  (-9.76–  -6.40)* | 1.90 (1.30–2.77)* | 2.35 (1.93–2.87)* | 1.02 (0.79–1.32) | 3.86 (3.04–4.89)* |
| *Indicate significant results with p < 0.05  ^1^Taking sick leave of at least one day | | | | | | |

Table S5: Results from logistic regression analyses comparing symptoms of participants with SARS-CoV-2 and Influenza with rhinoviruses

| **Symptom** | **Influenza (OR, 95% CI)** | **SARS-CoV-2 (OR, 95% CI)** |
| --- | --- | --- |
| fever | 12.85 (11.01–15.01)* | 4.41 (3.85–5.05)* |
| chills | 11.05 (9.50–12.87)* | 3.73 (3.27–4.25)* |
| rhinorrhea | 0.61 (0.52–0.72)* | 1.00 (0.85–1.16) |
| sneezing | 1.04 (0.91–1.20) | 1.21 (1.08–1.36)* |
| sore throat | 0.62 (0.54–0.72)* | 1.06 (0.94–1.19) |
| cough | 8.36 (6.60–10.77)* | 2.13 (1.88–2.42)* |
| dyspnea | 3.22 (2.77–3.73)* | 2.12 (1.86–2.41)* |
| headache | 4.35 (3.75–5.05)* | 2.53 (2.26–2.84)* |
| muscle and joint pain | 7.29 (6.28–8.47)* | 3.69 (3.23–4.20)* |
| chest pain | 5.52 (4.37–6.97)* | 2.81 (2.21–3.55)* |
| asthenia | 5.60 (4.83–6.50)* | 2.96 (2.63–3.32)* |
| anorexia | 8.25 (6.98–9.76)* | 3.41 (2.90–4.01)* |
| sputum | 1.72 (1.42–2.08)* | 0.88 (0.72–1.07) |
| watery eyes | 2.02 (1.60–2.53)* | 1.63 (1.33–2.00)* |
| nausea | 3.73 (3.01–4.61)* | 2.56 (2.09–3.13)* |
| vomiting | 4.70 (3.18–6.90)* | 2.68 (1.79–3.95)* |
| diarrhea | 2.39 (1.64–3.44)* | 2.24 (1.62–3.09)* |
| abdominal pain | 1.95 (1.46–2.58)* | 2.00 (1.57–2.54)* |
| absence of smell | 2.26 (1.72–2.95)* | 2.74 (2.20–3.40)* |
| absence of taste | 2.92 (2.22–3.83)* | 3.03 (2.40–3.81)* |
| nosebleed | 2.09 (1.41–3.04)* | 1.27 (0.85–1.85) |
| earache | 2.01 (1.48–2.69)* | 2.49 (1.95–3.15)* |
| *Indicate significant results with p < 0.05 | | |

Table S6: Cumulative incidence of the three different respiratory infections in the Dutch population

|  | **Symptomatic infections**  **(N, per 100,000 person-years)** | **Febrile, multi-symptom infections**  **(N, per 100,000 person-years)** |
| --- | --- | --- |
| ***2022/2023*** |  |  |
| **Rhinovirus** | 99,024 (50,656- 156,812) | 6,907 (3,537- 10,960) |
| **Influenza** | 17,245 (6,417-31,007) | 8,613 (3,302-15,314) |
| **SARS-CoV-2** | 63,359 (29,456-104,977) | 14,468 (6,752-23,928) |
| ***2023/2024*** |  |  |
| **Rhinovirus** | 91,151 (47,372- 142,973) | 6,050 (3,184- 9,443) |
| **Influenza** | 10,661 (4,209-18,835) | 5,655 (2,187-10,048) |
| **SARS-CoV-2** | 68,985 (34,341-109,989) | 15,351 (7,633-24,428) |
| ***2024/2025*** |  |  |
| **Rhinovirus** | 100,149 (51,000-157,373) | 7,092 (3,555-11,214) |
| **Influenza** | 21,768 (10,230-36,609) | 9,774 (4,604-16,363) |
| **SARS-CoV-2** | 41,163 (17,463-70,194) | 11,628 (4,940-19,874) |

Table S7: Cumulative cases of sick leave due to the three respiratory infections in the Dutch population

|  | **At least 1 day of sick leave**  **(N, per 100,000 person-years)** | **At least 3 days of sick leave**  **(N, per 100,000 person-years)** |
| --- | --- | --- |
| ***2022/2023*** |  |  |
| **Rhinovirus** | 10,262 (5,291- 16,221) | 2,624 (1,393- 4,066) |
| **Influenza** | 7,583 (2,950-13,394) | 4,568 (1,672-8,225) |
| **SARS-CoV-2** | 17,364 (7,985-28,863) | 9,260 (4,262-15,501) |
| ***2023/2024*** |  |  |
| **Rhinovirus** | 8,895 (4,686- 13,857) | 1,985 (1,446- 3,103) |
| **Influenza** | 4,545 (1,891-7,814) | 2,281 (990-3,866) |
| **SARS-CoV-2** | 14,698 (7,240-23,461) | 4,961 (2,467-7,919) |
| ***2024/2025*** |  |  |
| **Rhinovirus** | 10,188 (5,191-15,990) | 2,528 (1,291-3,970) |
| **Influenza** | 9,933 (4,745-16,506) | 4,479 (2,163-7,427) |
| **SARS-CoV-2** | 11,078 (4,654-18,963) | 3,873 (1,664-6,578) |

Table S8: Cumulative GP visits due to the three respiratory infections in the Dutch population

|  | **GP visits during infection**  **(N, per 100,000 person-years)** |
| --- | --- |
| ***2022/2023*** |  |
| **Rhinovirus** | 4,883 (2,537- 7,692) |
| **Influenza** | 3,068 (1,091-5,553) |
| **SARS-CoV-2** | 5,401 (2,576-8,827) |
| ***2023/2024*** |  |
| **Rhinovirus** | 3,988 (2,096- 6,236) |
| **Influenza** | 2,507 (1,020-4,373) |
| **SARS-CoV-2** | 3,273 (1,550-5,351) |
| ***2024/2025*** |  |
| **Rhinovirus** | 3,691 (1,827-5,833) |
| **Influenza** | 3,463 (1,644-5,777) |
| **SARS-CoV-2** | 3,239 (1,418-5,461) |

Table S9: Yearly reports of symptomatic acute respiratory infection episodes per participant

| ARI episodes per year (n) | Participants (%)^1^ | | |
| --- | --- | --- | --- |
|  | Total | < 65 years | 65+ years |
| 0 | 24.5 | 20.8 | 32.8 |
| 1 | 25.7 | 24.4 | 28.1 |
| 2 | 19.5 | 19.9 | 18.3 |
| 3 | 12.5 | 13.5 | 10.2 |
| 4+ | 17.8 | 21.5 | 10.6 |
| ^1^Participants with at least 3 weekly reports | | | |

Supplementary figures

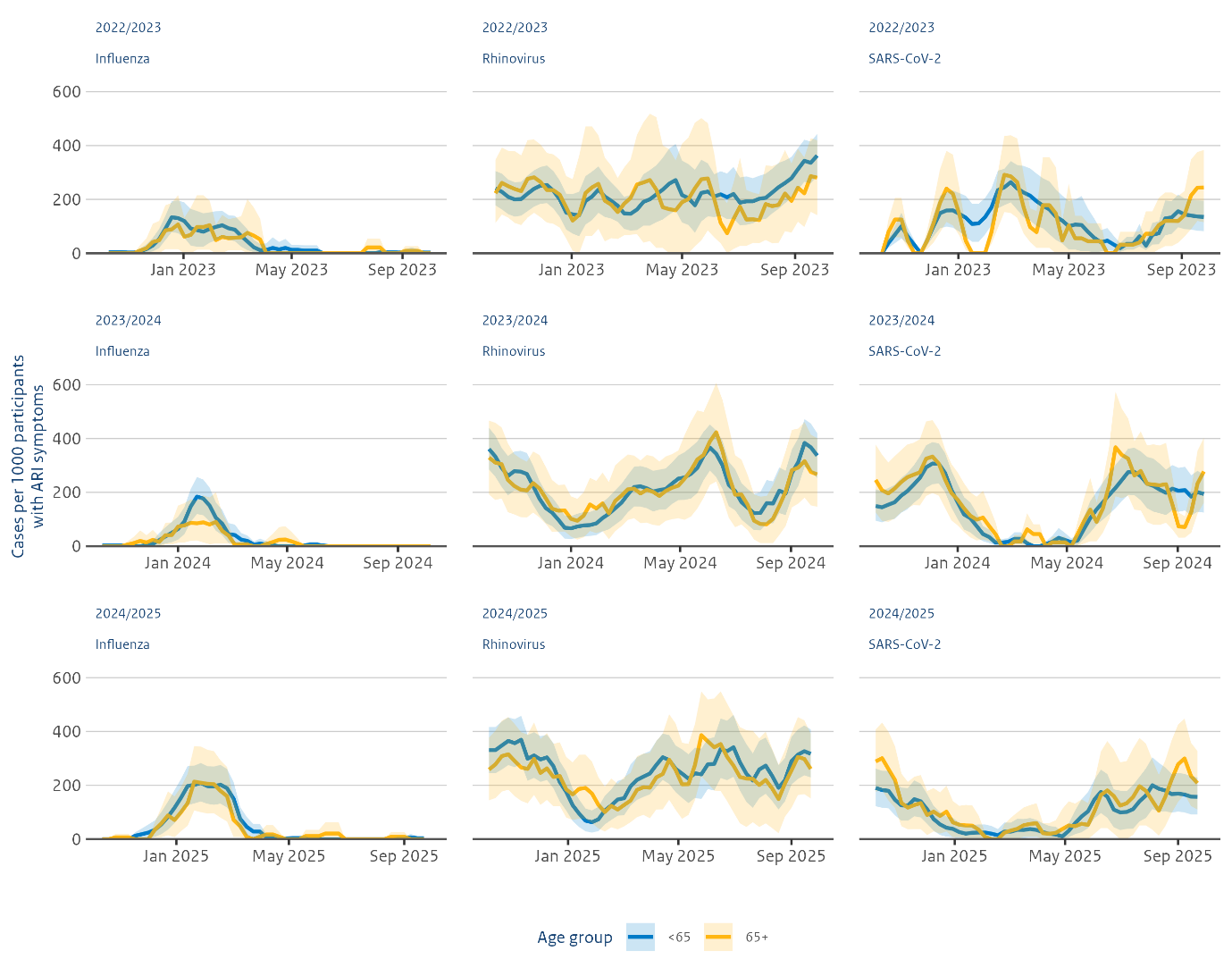

**Figure S1: Weekly incidence of acute respiratory infections attributably to Influenza, rhinovirus and SARS-CoV-2 stratified by age group**

Estimates are based on randomly sampled participants with acute respiratory infection (ARI) who submitted nose and throat swabs. Estimates for seasons 2022/2023 and 2023/2024 are corrected to account for differences in sampling strategy. Ribbons indicate 95% CI from 1,000 bootstraps.

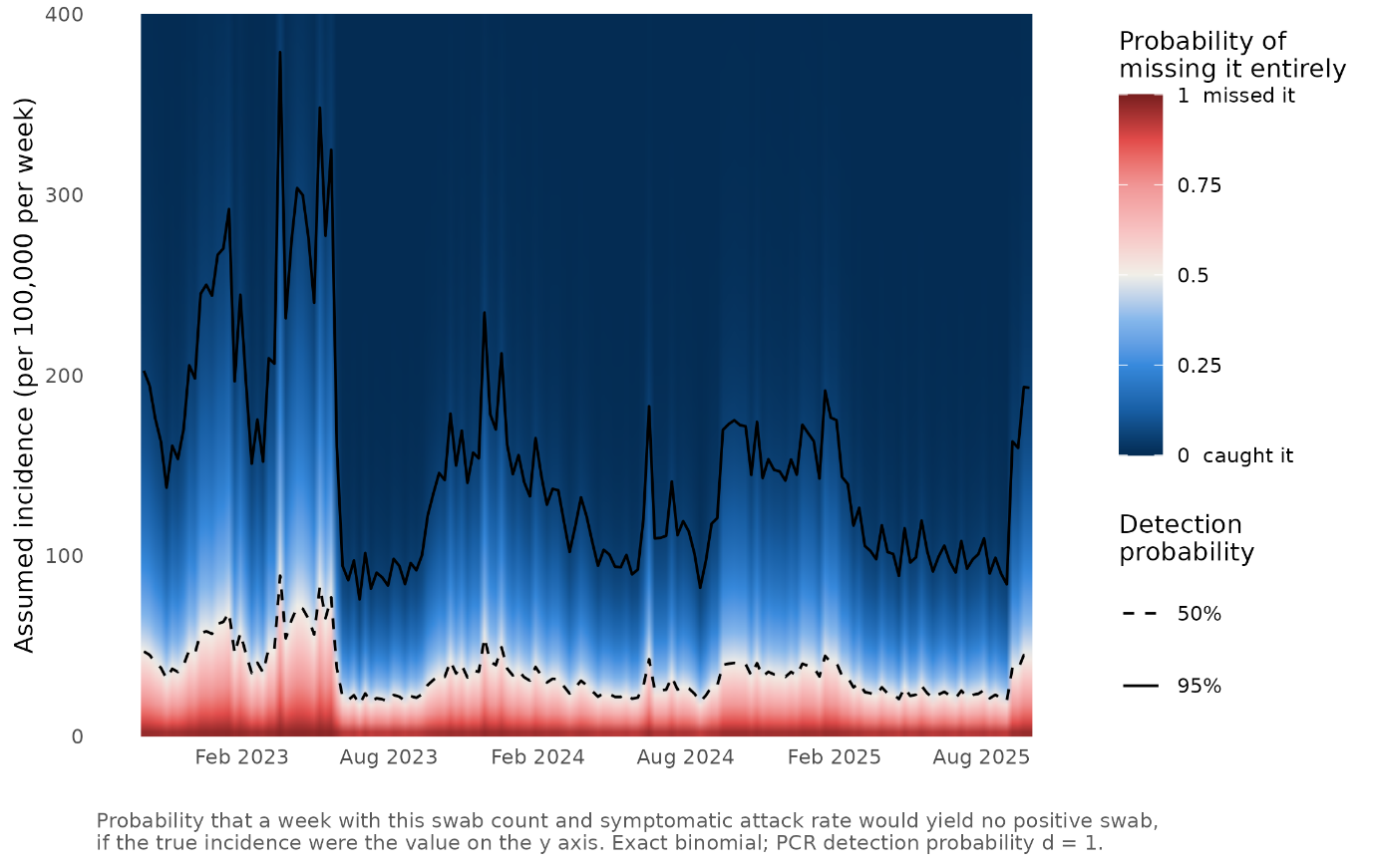

**Figure S2: Detection probability of estimated weekly pathogen-specific incidence**

Heatmap showing for each week and assumed pathogen-specific symptomatic incidence, the probability that our surveillance system would yield no positive NTS, given the weekly number of collected NTS and ARI incidence (PCR detection probability d = 1). Darker red colors indicate a higher probability of finding no positive NTS, i.e. missing the circulation of that pathogen. Darker blue colors indicate a higher probability of finding a positive NTS, i.e. detecting the circulation of that pathogen. The solid black line indicates 95% detection probability, and the dashed line indicates 50% detection probability. NTS = nose and throat swab.

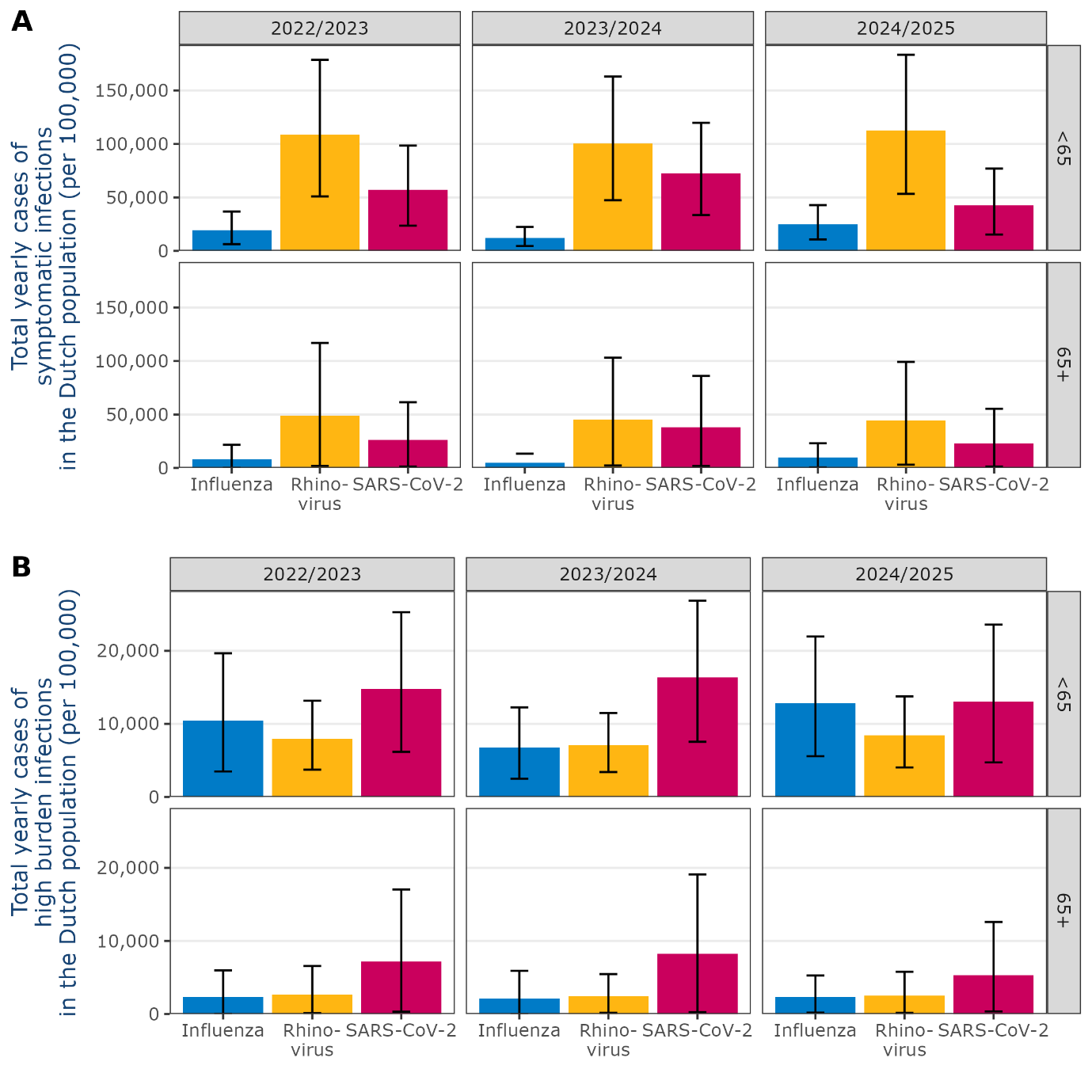

**Figure S3: Total yearly cases of respiratory viruses in the Netherlands across age groups**

Top panel (A) summarizes the total yearly cases of acute respiratory infections in the Netherlands caused by SARS-CoV-2, rhinovirus and influenza virus per 100,000 persons per season-year stratified by age groups. The lower panel (B) shows the total yearly multi-symptom infections (more than six symptoms including fever) caused by SARS-CoV-2, rhinovirus and influenza per 100,000 persons per season-year stratified by age groups. Error bars indicate 95% CI from 1,000 Monte Carlo simulations.

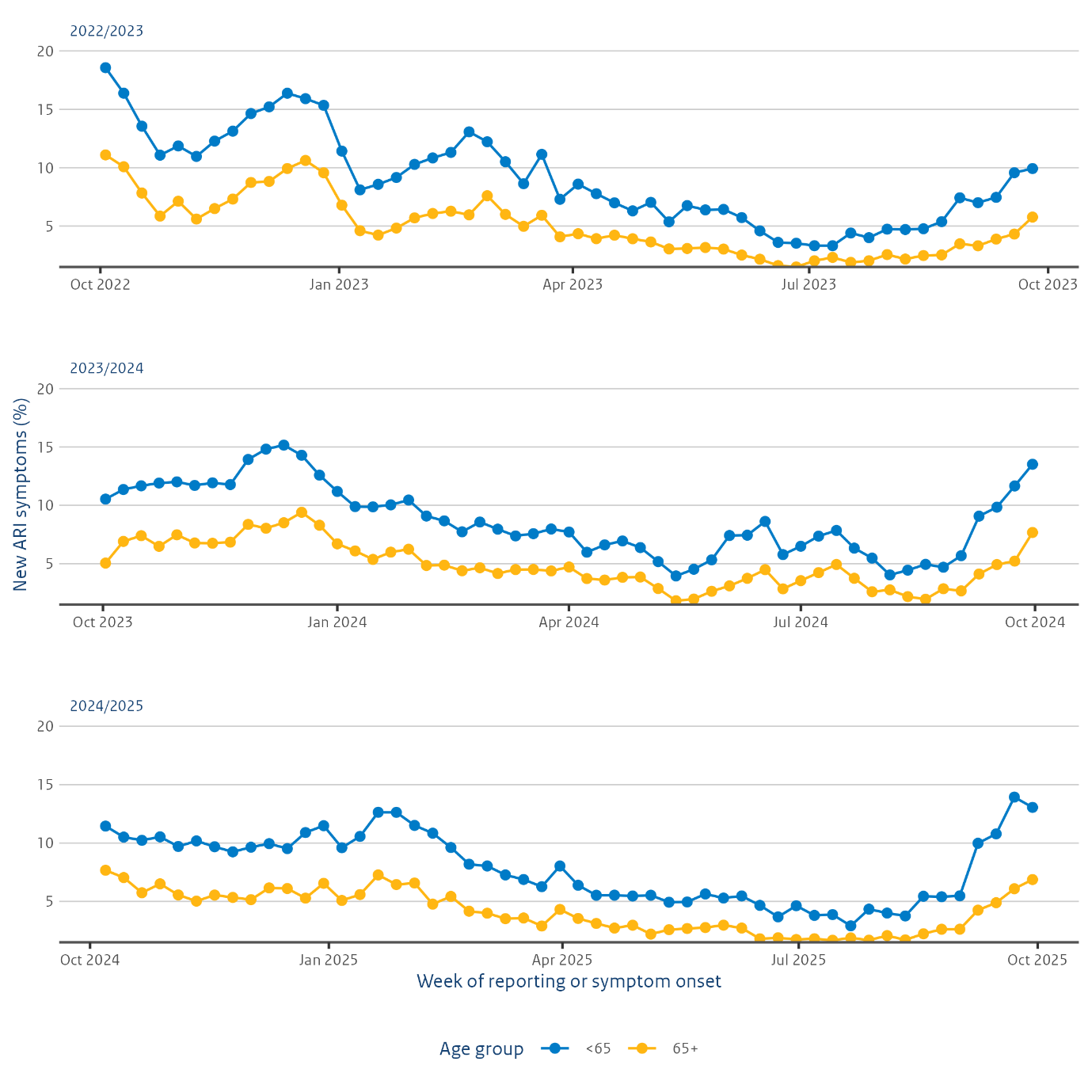

**Figure S4: Weekly reports of acute respiratory infection symptoms among Infectieradar participants**

Figure shows the weekly reports of acute respiratory infection symptoms stratified by age group and season-year.

Supplementary material A: Correction of differences in sampling strategy

To account for differences in sampling procedures between study periods, we applied a correction approach to estimate the underrepresentation of SARS-CoV-2 samples in the random selection of nose- and throat swabs among participants with acute respiratory infection (ARI) episodes during the 2022/2023 and 2023/2024 season-years.

*Estimation framework for 2022/2023 and 2023/2024*

To obtain pathogen distributions that were comparable across seasons, we adjusted the weekly random sample to account for SARS-CoV-2-positive participants who were not included in the random multiplex testing stream. For each calendar week $t$, the proportion of participants with ARI reporting a positive SARS-CoV-2 self-test $p_{t}$ was calculated using all symptom reports submitted that week. Let $n_{t}$ denote the number of specimens included in the random sample in week $t$.

Assuming that the weekly self-test positivity proportion reflected the proportion of symptomatic participants diverted to the dedicated SARS-CoV-2 testing stream, the number of SARS-CoV-2-positive specimens missing from random sample was estimated as:

$$m_{t}=n_{t}*p_{t}$$

where $m_{t}$ represents the number of additional SARS-CoV-2-positive samples expected in the random sample under a unified sampling scheme.

The corrected weekly sample size was then defined as:

$$n_{t}^{*}=n_{t}+m_{t}$$

Consequently, the weekly proportion of SARS-CoV-2 was calculated as by dividing the number of weekly SARS-CoV-2 samples from the random sample plus the missing SARS-CoV-2 samples $m_{t}$ divided by the corrected weekly sample size $n_{t}^{*}$.

This approach assumes that the proportion of positive self-tests among ARI participants provides an unbiased estimate of the proportion of SARS-CoV-2-positive individuals excluded from the random multiplex testing stream and that the random sample remained representative of the remaining symptomatic population.

Supplementary material B: Surveillance sensitivity and design prevalence

We calculated the surveillance sensitivity and design prevalence of our participatory surveillance system to quantify the minimum detectable pathogen-specific incidence that we are able to detect with our given population and sample size. For this we recorded for each week $w$, the number of submitted weekly questionnaires $N_{w}$, the number of participants with new ARI episodes meeting the swabbing criteria $S_{w}$, and the number of collected NTS from these episodes $m_{w}$. The weekly ARI-attack rate was defined as

$$s_{w}=\frac{S_{w}}{N_{w}}$$

We let $i_{w}$ denote the true weekly incidence of virus-positive ARI episodes and $d$ the probability that the PCR test detects infection in a truly infected symptomatic individual. For simplicity for this analysis, we assumed $d=1$.

For a given incidence $i_{w}$, the proportion of ARI episodes caused by the virus is:

$$p_{w}=\frac{i_{w}}{s_{w}}$$

and the probability that one NTS is PCR-positive is $d*p_{w}$. Assuming independence of swabs, the surveillance sensitivity, i.e. the probability that at least one of the PCR-positive swabs is observed in week $w$ is:

$${SSe}_{w}=1{-(1-d*\frac{i_{w}}{s_{w}})}^{m_{w}}$$

Next, we inverted the above relationship to obtain the weekly design prevalence, i.e. the smallest weekly incidence $i_{q}$ that would be detected with a probability $q$ in week $w$. Solving ${SSe}_{w}\left( i_{q} \right)=q$gives:

$i_{q}= \frac{s_{w}}{d}[1-{(1-q)}^{\frac{1}{m_{w}}}$]

For $q=0.95$ and sufficiently large $m_{w}$, this expression is well approximated by $i_{0.95}\approx\frac{3s_{w}}{\left( m_{w}d \right)},$an adaptation of the classical “rule of three”. We report design prevalences as per 100 000 participant incidences.

Supplementary material C: Estimation of background incidence from weeks with zero detections

To quantify the maximum virus-specific background incidence that is compatible with repeated weeks with no detected cases, we used an extension of the rule of three applied across multiple weeks with no PCR-positive swabs for each specific virus.

For each consecutive week $w$ with no detections, we divided the number of NTS $m_{w}$by the weekly ARI attack rate $s_{w}:$

$$r_{w}= \frac{m_{w}}{s_{w}}$$

We then summed these ratios over the weeks with no virus-specific samples $W_{0}$:

$$R=\sum_{w\in W_{0}} r_{w}$$

Using the rule of three as an approximation to the upper 95% bound in a binomial setting, we defined the corresponding background incidence $\lambda_{i}$ of virus-specific symptomatic episodes as:

$$\lambda_{i}\approx\frac{3}{R}$$

This quantity can be interpreted as the maximum virus-specific incidence that would still be compatible with a 5% probability of observing no positive samples across $W_{0}$ weeks, given the observed sampling intensity and ARI attack rates in those weeks. In other words, if the true incidence among symptomatic episodes were higher than $\lambda_{i}$, the probability of observing no virus-specific positive swabs across all those weeks would be less than 5%.
